# Prioritized or Uniform? Strengthening Health Equity Considerations for Public Health Emergency Preparedness – An environmental scan

**DOI:** 10.64898/2026.12.15.26370277

**Authors:** Christine Fahim, Sierra J. Sweet, Claire R. Gapare, Lames Danok, Jamie M. Boyd, Adrienne K. Chan, Sulaiman Lakoh, Sharmistha Mishra, Bailah Molleh, Beate Sander, Stephen Sevalie, Sharon E. Straus, Antoinette Handley, Stefan Baral

## Abstract

**Introduction:** Pandemics do not impact all members of the population evenly. Risk heterogeneity is well studied in chronic infectious disease pandemics such as HIV and tuberculosis, but less so in rapidly emerging infectious diseases. Consequently, it is vital to consider whether the public health policies implemented in response to a rapidly emergent infectious disease pandemic address or exacerbate disparities. We assessed whether Ontario, Canada’s COVID-19 policies were implemented uniformly or prioritized specific populations, and whether prioritization rationale referenced health equity.

**Methods:** An environmental scan of Ontario public health COVID-19 strategies (January 2020– May 2022) was conducted using the Canadian Institute for Health Information (CIHI) COVID-19 Intervention Timeline. Strategies were grouped into CIHI-defined categories and double-coded as “uniform” (applied across populations without intending to reduce disproportionate risks) or “prioritized” (intended to reduce disproportionate risks of acquisition, transmission, and/or severity for specific populations).

**Results:** Of the 484 included strategies; 381 (78.7%) were uniform and 103 (21.3%) prioritized. “Distancing,” “Travel,” and “Public Information” strategies were entirely uniform (n=133, 100%). However, half of “Health Services” (n=9, 50.0%) and nearly half of “Vaccine” (n=45, 48.4%) strategies were prioritized. Health equity considerations were cited in 40.8% of prioritized strategies (n=42). Prioritized strategies became more prominent and comparable to the proportion of uniform strategies more than one year into the pandemic response; these strategies focused largely on vaccines and the health workforce.

**Conclusions:** The limited use of prioritized strategies in the early phase of a rapidly progressive infectious disease pandemic signals a need to embed a health equity lens at the onset of the response.

**Key Messages:**

- **What is already known on this topic:** Pandemics affect populations unevenly. While risk heterogeneity is well documented in chronic infectious disease epidemics, it is less studied in rapidly emerging infectious diseases.
- **What this study adds:** This study was needed to examine response to the COVID-19 pandemic to explore how populations with differing risks were considered. Most of the identified strategies (78.7%) were applied uniformly. Prioritized strategies were concentrated in vaccines and workforce measures and became more prominent over one year into the response. Health equity language was used inconsistently and was cited as a rationale in fewer than half of the prioritized strategies.
- **How this study might affect research, practice or policy:** The limited use of prioritized strategies early into the COVID-19 response demonstrates a gap in pandemic preparedness and does not align with existing public health recommendations. A health equity lens should be embedded at the onset of a rapidly emerging infectious disease response.

## INTRODUCTION

Pandemics do not impact all members of the population evenly. While risk heterogeneity is well studied in chronic infectious disease pandemics such as HIV and tuberculosis, it is less studied in rapidly emergent infectious disease pandemics.^[1]^ Consequently, it is vital to consider whether the public health policies implemented in response to a rapidly emergent infectious disease pandemic address or exacerbate those disparities. In infectious disease epidemics, implementing one-size-fits-all, or uniform, public health policies without considering the underlying disparities in severity or transmission risks widens health inequities.^[2]^ By definition, a uniform public health strategy is applied universally across populations or context without the intent to reduce disproportionate risks of acquisition, transmission, and/or severity. For example, the COVID-19 pandemic disproportionally affected marginalized populations, including low-income communities, racial and ethnic minorities, people experiencing homelessness, Indigenous communities, and rural populations.^[3]^ During COVID-19, uniform strategies such as stay-at-home orders disproportionately affected essential and frontline workers, many of whom were from socioeconomically disadvantaged backgrounds.^[3]^ These workers had to continue in-person duties despite elevated exposure risks, making compliance with stay-at-home mandates difficult.^[4,5]^ This disparity resulted in higher infection and mortality rates among essential workers, particularly in lower-income populations, who often lacked adequate workplace protections and faced economic insecurities.^[3,6,7]^ Furthermore, stay-at-home mandates led to significant increases in unemployment, particularly impacting wages, work hours, and job stability, with the most severe consequences felt by younger, less educated, and minority populations.^[4]^

This environmental scan aimed to explore the distribution of uniform and prioritized (i.e., intending to reduce disproportionate risks of acquisition, transmission, severity and/or socioeconomic impacts) COVID-19 strategies in Ontario, Canada. Where possible, we documented the populations that were prioritized and explored whether strategies explicitly mentioned health equity factors in their prioritization rationale.

## METHODS

We conducted an environmental scan of COVID-19 public health policies or interventions, hereafter referred to as ‘strategies’, targeting the province of Ontario at a provincial or federal level. We conceptualize public health strategies as intentional, structured, evidence-informed interventions designed to address differential risk and inequities shaped by socioeconomic and structural determinants that influence disparities in exposure, vulnerability, and health outcomes across populations.^[8–10]^

### Context

Ontario is the most populous of the ten Canadian provinces (>14 million as of 2021);^[11]^ provinces in Canada deliver public health and healthcare to their own populations. While Ontario is the geographical focus of the scan, Canada-wide level strategies were included to understand the federal context in which the province is situated and impacted by. We adapted methods from Canada’s Drug Agency’s Environmental Scan Process to conduct this scan, as this study was conducted prior to publication of the RADAR-ES reporting guidance.^[12]^ To identify relevant strategies, we leveraged the publicly available *Canadian COVID-19 Intervention Timeline tool*, which lists COVID-19 strategies implemented at the federal level and across all provinces/territories.^[13]^ Strategies are grouped into ten categories (see Appendix A, Table 1). This tool was developed by the Canadian Institute for Health Information (CIHI), an independent, not-for-profit organization that provides data relevant to healthcare across Canada.^[13]^

### Search Strategy

We downloaded .CSV files for all COVID-19 strategies implemented at the federal level (Selected Jurisdiction: Canada) and in Ontario (Selected Jurisdiction: Ontario) from CIHI.^[13]^ Strategies implemented between January 1, 2020, and May 31, 2022 (the date CIHI completed updates of their tool) were included. This timeline represents the first four COVID-19 waves in Canada, including the spread of the SARS-CoV-2 wild-type, Alpha, Delta, and Omicron variants.^[14]^

Any entries with incomplete data sources (e.g., broken web links) were supplemented manually. We inputted these data using past versions of the cited webpage, or by conducting an online search using keywords from the strategy’s description. Only official pages from governing bodies were used to supplement information.

### Inclusions/Exclusions

Strategies implemented at the federal and Ontario level were included. Strategies that were announcements (e.g., announcement that Canada had procured vaccines), developed or provided at the municipal or regional level, implemented by non-profit or non-governmental organizations, or implemented in provinces outside of Ontario were excluded.

Additionally, we identified strategies that were ‘re-openings’ (i.e., the loosening of previous strategies, such as gathering restrictions) or ‘rollbacks’ (i.e., the lifting of previous strategies). Rather than including them in the primary analysis, we reported these separately for a number of reasons. First, there is an important conceptual difference between the original policy, and the undoing of that policy, represented by this set of strategies. Second, we sought to avoid potentially inflating the number of uniform strategies and potentially double-counting the first wave of uniform strategies by including their rollback. Third, the reasoning behind these “reopening” or “rollback” strategies was not always clearly provided and so the rationale as to whether these were uniform or prioritized could not be coded consistently. Specifically, we were unable to consistently determine whether these strategies were implemented in response to changing SARS-CoV-2 transmission rates, to benefit at-risk populations, or to reduce the impact of a previous strategy that had unintentionally negatively impacted a subset of the population. For example, the uniform strategy to close schools^[15]^ was followed by a prioritized rollback strategy to reopen schools to alleviate the mental health burden that school closures had on teachers, students and families.

### Data Abstraction and Analysis

The exported CIHI data included: entry ID (a unique alpha-numeric identifier assigned to each strategy), jurisdiction (only Canada and Ontario were included), strategy category (i.e., Closures/Openings, Financial and Economic, Vaccine, Public Information, Health Workforce, Distancing, Travel, Case Management, Health Services, and State of Emergency), type (see Appendix A), description of strategy, organization leading/mandating the strategy, and date implemented. For each entry ID, we also extracted the strategy’s data sources (i.e., links to webpages), action (whether the strategy was a tightening or easing of restrictions, or both), and level of implementation (i.e., the province of Ontario or the federal level) (see Appendix A).

Researchers then coded the strategies as uniform or prioritized. Definitions for uniform or prioritized were informed by literature on socio-ecological models and health equity frameworks for COVID-19 prevention and severity.^[8–10]^ Strategies were classified as *uniform* if they were applied universally across populations or contexts without the intent to reduce disproportionate risks of acquisition, onward transmission, and/or severity (e.g., ON278, mandating the use of face coverings in all public indoor settings), or if they intended to strengthen the healthcare system’s general capacity (e.g., ON622, which increased enrolment for nursing education programs to meet the rising demand for workers). Strategies were classified as *prioritized* if they intended to reduce disproportionate risks of acquisition, onward transmission, and/or severity for a subset of the population or context (e.g., ON385, the first phase of COVID-19 vaccination roll-out, which prioritized populations such as residents and staff of congregate living settings and adults in Indigenous communities). ‘Disproportionate risks’ included biological factors that lead to differences in risk severity (e.g., age), upstream factors that lead to inequities (e.g., working in an environment with higher exposure risks) or disproportionate impact of COVID-19 (e.g., financial losses due to business closures) (see Appendix B).^[16–18]^ Any explicit mentions of health equity considerations for uniform and prioritized strategies were recorded. Where available, populations intended to benefit from prioritized strategies, and the rationale provided for the prioritization was recorded. We also used field notes to note any reported disproportionate impacts of uniform strategies (e.g., ON009, which closed schools and had a disproportionate impact on students), which were discussed with the broader research team to contextualize the findings in the discussion.

As preparation for the classification coding, the research team completed calibration exercises. First, two researchers (LD, JP) independently coded 10 strategies as either uniform or prioritized, then resolved any discrepancies to refine the coding definitions (see Appendix B). Following this, six researchers (CRG, LD, SJS, JMB, CF, JP) independently coded the same 50 strategies. All discrepancies in coding were reviewed and discussed.

All strategies were then double-coded by three researchers (LD, SJS, JP) in rounds of 150-250 strategies. This double coding had substantial agreement (κ = 0.75); any disagreements were resolved by another researcher (CRG, CF, JMB). All coded strategies were reviewed by the broader research team (CF, CRG, LD, JMB, SJS, AH, SB, SM). For prioritized strategies, CRG analyzed the stated justifications for why specific populations would benefit from the strategy and themed these to describe their objectives and target populations (e.g., supporting frontline workers).

### Reflexivity Statement

Our team included processes to reflect on biases and to promote reflexivity throughout the project.^[19]^ These reflections aimed to embed intersectionality and equity considerations in the study, while minimizing potential biases.

Members of our team have contributed to COVID-19 work examining inequities and developing supports for Long-Term Care and Retirement Homes (SES, CF, JMB, CRG, AKC, SJS, LD), populations experiencing homelessness (CF, CRG, JMB, SB, SES, SM), older adults (JMB, CF, SES), the political economy of epidemics (AH), and the impact of socioeconomic status and structural determinants on transmission of SARS-CoV-2 (BS, BM, SL, SM, SS). Project team members held a variety of roles during COVID-19, including researchers, advisors to policymakers, and clinicians.

## RESULTS

Overall, 678 strategies were identified (Fig. 1). Strategies were excluded if they were implemented outside of Ontario (n = 24), were announcements (n = 14), or if the extracted data from CIHI did not match the information in its data source (n = 1), if the strategy was not implemented (n = 1), or if the strategy was a re-opening or rollback (n = 154).

**Fig. 1.**
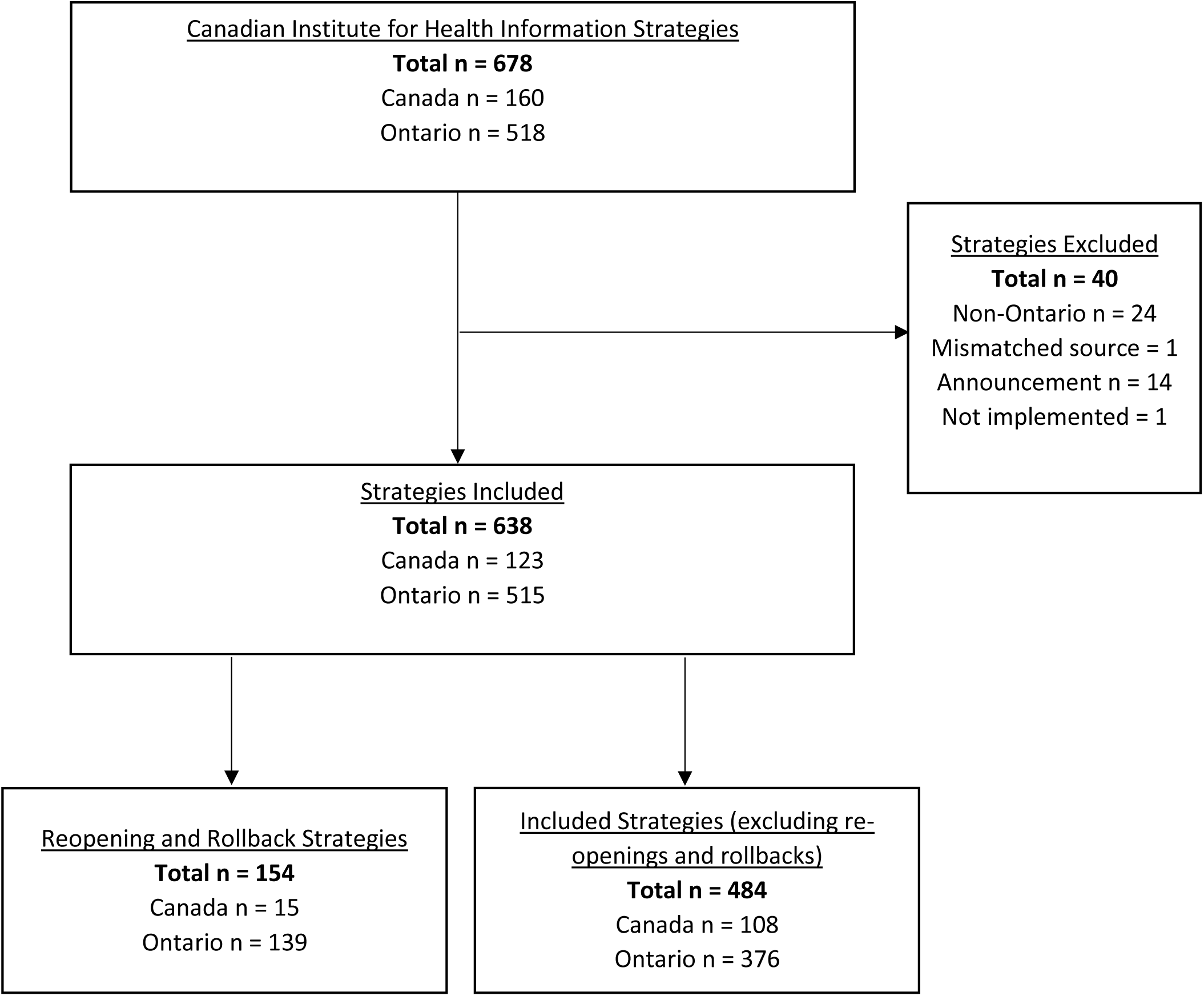
PRISMA flow chart for the collection of COVID-19 public health strategies

The final dataset included 108 strategies at the federal level and 376 strategies at the provincial level (Fig. 1).

Fig. 2 shows the strategy categories classified as uniform or prioritized (see Appendix C for the data used in Fig. 2, and Appendix D for the raw dataset, including the data sources for each strategy). Of the 484 strategies, 381 (78.7%) were uniform and 103 (21.3%) were prioritized. The same trend was observed across provincial strategies (80/296 prioritized, 21.3%) and federal strategies (23/108 prioritized, 21.3%).

**Fig. 2.**
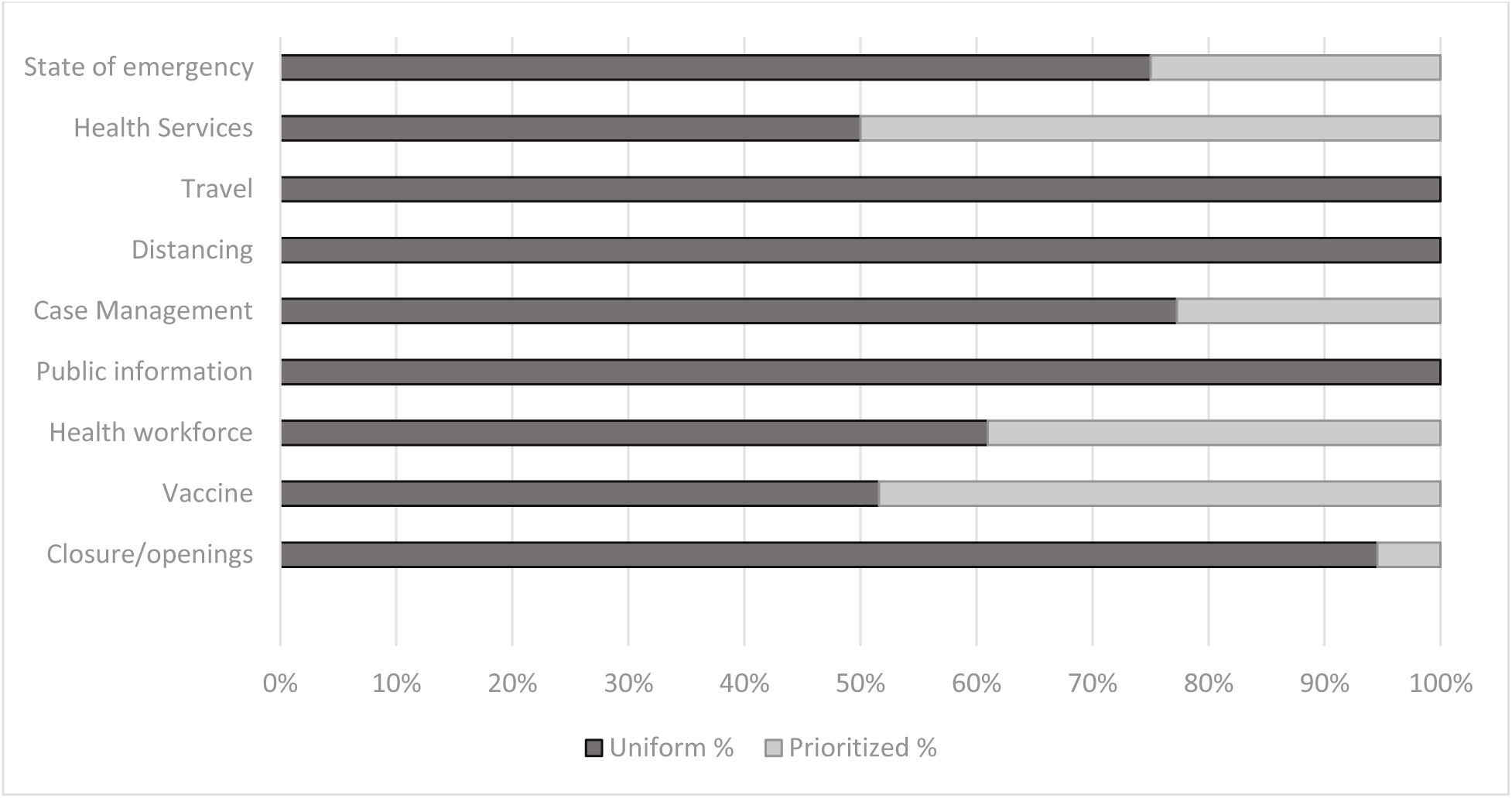
Percent of uniform versus prioritized strategies by strategy category without re-opening and rollback strategies

The most common strategies were related to “Closure/Openings”, with 110 strategies (94.5% uniform, 5.5% prioritized). “Vaccine” and “Health Workforce” strategies represented 93 (19.2%) and 82 (16.9%) of the strategies respectively. Forty-five (48.4%) of the “Vaccine” and 32 (39.0%) of the “Health Workforce” strategies were prioritized. Of the 44 (9.1%) “Case Management” strategies, 34 (77.3%) were uniform and 10 (22.7%) were prioritized. “Health Services” had 18 (5.4%) strategies of which 9 (50.0%) were uniform and 9 (50.0%) prioritized. “Distancing” and “Travel” strategies represented 46 (9.5%) and 33 (6.8%) of the strategies, and were all uniform. Examples of uniform and prioritized strategies in each category are provided in Table 1.

**Table 1.** Select examples of uniform or prioritized strategies, by category.

| **Strategy** | **Strategy Examples** |  |
|  | **Uniform** | **Prioritized** |
|---|---|---|
| Case Management | ON469: 300 case managers and contact tracers hired for a total of 5,600 across the province.<br>ON686: Rapid antigen test kits for COVID-19 have been delivered to more than 2,600 work sites across the province. | CAN288: \$17.8 million to be funded for a Safe Voluntary Isolation Site for temporary foreign agri-workers in Windsor-Essex.<br>ON358: COVID-19 rapid tests deployed to rural/remote communities and hotspot regions. |
| Closures/openings | ON203: First post-secondary school closure in province (33).<br>ON432: Public and private elementary and secondary school students moved to teacher-led remote learning (7 public health regions). | ON486: Emergency child care program eligibility expanded (includes individuals working in the construction sector and the transportation sector).<br>ON305: Personal protective equipment provided to reopen First Nation schools safely. |
| Distancing | ON008: Recommendation to avoid gatherings of more than 250 people issued.<br>CAN026: Recommendation for the adoption of work-from-home policies issued. | No prioritized strategies. |
| Health services | ON655: Elective surgeries and non-urgent activities delayed.<br>CAN098: Investment of \$240.5 million in virtual care and mental health tools announced | ON024: Recommendation to restrict visitor access to long-term care to essential visitors issued.<br>ON030: Recommendation to restrict visitor access to acute care to essential visitors issued. |
| Health workforce | ON669: Order issued allowing health professionals to engage outside of their regular scope of practice to alleviate effects of COVID-19 outbreak.<br>ON065: Order providing public health units the authority to make staffing decisions to support surge capacity issued. | CAN103: Deployment of Canadian Armed Forces to support long-term care facilities in Ontario announced.<br>CAN382: Extended the Red Cross support being sent to Ontario Long-Term Care and Retirement Homes. |
| Public information | CAN006: Recommendation for the use of face masks issued.<br>ON278: Use of face masks in all indoor public spaces mandated (with limited exemptions—e.g., corrections and developmental services). | No prioritized strategies. |
| State of emergency | ON020: Provincial state of emergency declared. | N/A. |
| Travel | CAN025: Travel advisory warning against all cruise ship travel issued.<br>CAN014: Requirement of a quarantine plan for all returning international travelers prior to entry announced. | No prioritized strategies. |
| Vaccine | ON689: Individuals who got 1st-dose vaccine outside province must provide proof of vaccination & register through local public health unit before booking 2nd dose.<br>CAN221: Pfizer-BioNTech COVID-19 vaccine for use in people 16 years of age and older authorized. | ON811: 4th dose (booster) available to residents of long-term care settings if at least 3 months have passed since 3rd dose.<br>CAN361: Updated advice for immunocompromised individuals to include an additional dose following the 1-or 2-dose series. |

*Note.* Strategies are labelled with their assigned entry IDs for ease of reference. The ID includes whether the strategy is federal-level (CAN) or Ontario-level (ON), as well as the unique number assigned to each strategy.

In early 2020, uniform strategies dominated and focused mainly on closures/openings, travel and health workforce measures. The same trend was observed in late 2020, where the dominating strategies of closures/openings, public information and distancing mostly represented uniform measures (Fig. 3). The onset of vaccines demonstrated a more balanced proportion of uniform versus prioritized strategies, although the total number of overall strategies was lower. Prioritized strategies ranged from 41%-64% of all strategies between August-October in 2021 before dropping to 40%-50% in November-December 2021. See Figure 3.

**Fig. 3.**
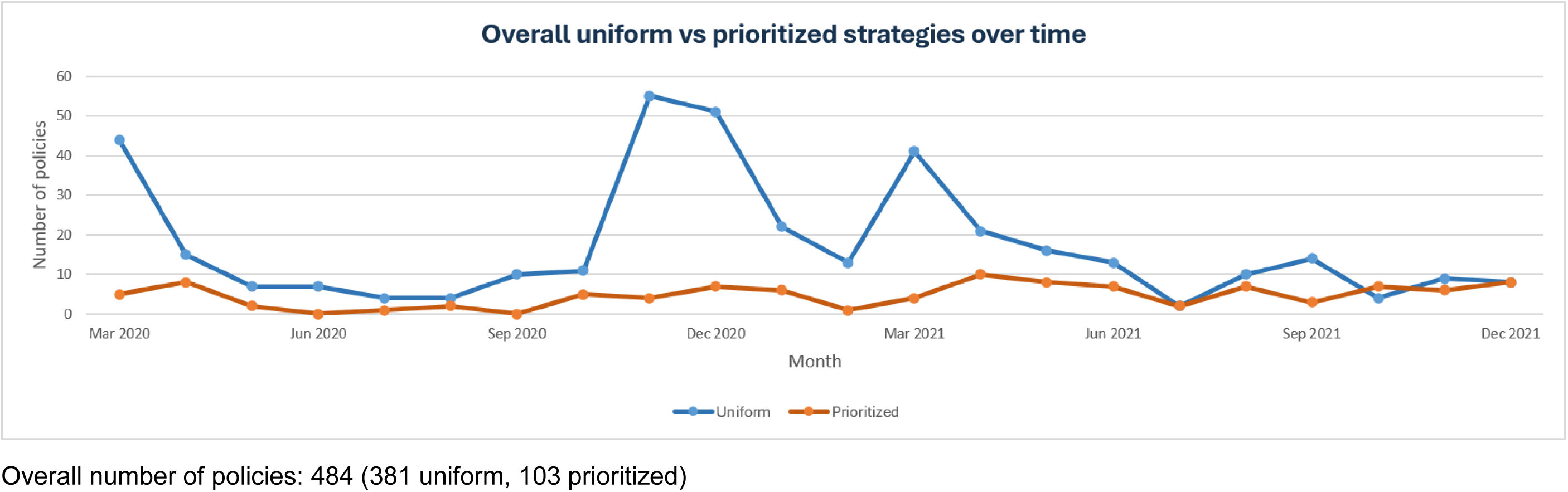
Overall uniform and prioritized strategies, over time

### Populations considered in prioritized strategies

We extracted target populations intended to benefit from the policy in 34% of included strategies, although the rationale on how the populations were intended to benefit was not consistently provided. The most commonly prioritized populations included residents and staff of Long-Term Care and Retirement Homes and other congregate settings such as shelters (specifically observed in Ontario policies), Indigenous communities (prioritized in both Ontario and federal policies, with a greater proportion in federal policies), and the workforce (including health workers, more commonly reported in Ontario policies). Other cited populations in the prioritized strategies included students with special needs, researchers and post-doctoral fellows, immunocompromised individuals, women and children, racialized communities, rural and remote communities, immigrant workers and immigrants, people with disabilities, youth, caregivers, individuals experiencing homelessness, veterans, LGBTQ2 populations, Canadian citizens and permanent residents abroad, essential and frontline workers, and people living in geographical regions with higher per capita rates of SARS-CoV-2.

### Re-opening policies

Of the 154 re-opening policies, 143 (92.9%) were uniform and 11 (7.1%) were prioritized. As anticipated, “Closure/Opening” strategies were the most common, with 67 strategies; 62 (92.5%) of these strategies were uniform and 5 (7.5%) were prioritized. There were 8 “Health Services” strategies, 2 (25.0%) of which were uniform and 6 (75.0%) prioritized. “Health workforce” (4 strategies), “Public information” (28 strategies), “Distancing” (28 strategies), “Travel” (16 strategies), and “State of emergency” (3 strategies) strategies were all uniform.

### Health equity language and considerations

Of the 103 prioritized strategies, 42 (40.8%) explicitly mentioned health equity or factors related to health equity as part of their rationale for prioritization. Health equity rationales included:

- Addressing historical vulnerabilities and disproportionate impacts. This was exemplified by emergency wage enhancements for frontline workers and vaccination rollouts targeting Indigenous communities and high-risk populations such as older adults.
- Supporting essential services and frontline workers through the redeployment of staff to high-need sectors, including the deployment of the Canadian Armed Forces to assist with staffing and infection control in Long-Term Care facilities, as well as implementing community-specific responses such as deploying Canadian Rangers to remote areas and partnering with the Red Cross to address staffing needs in Long-Term Care Homes and Retirement Homes.
- Promoting equity in access to healthcare and basic needs. Examples included prioritization of vaccine distribution in geographical “hot-spot” areas.
- Mitigating the mental health impacts of uniform strategies. This included investments in mental health and social support services to address the psychological toll of strategies. Students were identified as a prioritized population in reopening plans, given the documented effects of prolonged isolation on their mental health, wellbeing, and development.
- Strengthening public health through vaccination strategies involved early vaccine access for Long-Term Care residents, and expanding third-dose eligibility. Guidance around key populations for early vaccine access was informed by frameworks such as the “*Public health ethics framework: A guide for use in response to the COVID-19 pandemic in Canada*”.

## DISCUSSION

This study aimed to assess whether responses were uniform or prioritized in the early phases of a rapidly emergent infectious disease pandemic. Our study demonstrates that prioritization was not a defining feature of the early pandemic response. Although prioritization eventually increased, this happened over one year into the COVID-19 pandemic. The prioritized strategies were concentrated in vaccines and health workforce measures, suggesting a shift from broad population-wide controls early in the COVID-19 response towards more targeted vaccine and workforce measures over time. This highlights an important gap in pandemic preparedness in that the identification and prioritization of population-specific needs should not emerge reactively over the course of a pandemic, but should be considered at the onset of the response.

Experience from previous pandemics has shown that the ability to follow public health measures is shaped by social, socioeconomic and structural conditions. Although previous reports called for health equity to be considered from the outset of the pandemic response, our findings suggest that these recommendations were not adequately applied to the COVID-19 pandemic.^[20,21]^ Ontario relied heavily on uniform measures to enable rapid implementation, reduce population-wide risk and protect health system capacity. However, these measures did not sufficiently consider differential exposure, vulnerability, or the ability of at-risk populations to benefit from measures.^[6,22]^

While recognizing the difficult decisions facing policymakers amidst evolving scientific evidence and pressure to rapidly curb widespread transmission, our results nevertheless reflect missed opportunities to identify and support those most at-risk.^[23,24]^

We previously reported that shelter-in-place mandates and closure of nonessential businesses in Toronto, Canada could not be followed by approximately half of Canada’s working population whose occupations did not allow for remote work.^[25]^ COVID-19 case and death rates per capital were 3.3-fold and 2.5-fold higher, respectively, in neighbourhoods with higher rates of essential workers.^[25]^ Despite the availability of such data early into the COVID-19 pandemic, for the first year of the response, there was little evidence of prioritized strategies at the provincial level to support these populations to follow public health measures.

A shift was observed when vaccines became available, and nearly 50% of all vaccine strategies were prioritized. Ontario’s vaccine prioritization and allocation approach was aligned with the National Advisory Committee on Immunization guidance,^[26]^ which emphasized health equity, feasibility, and minimizing disproportionate harms in vaccine rollout decisions. Some populations, including residents of high-density neighborhoods, were prioritized later in the vaccine rollout, after case rates showed disproportionate impacts.^[27,28]^ Others were prioritized earlier based on perceived risks of transmission or severity, or in recognition of systemic inequities. These populations included residents of Long-Term Care Homes^[3,7]^ who faced increased severity risk^[29,30]^ and Indigenous populations, particularly those in remote and fly-in communities, whose vaccine access was prioritized in recognition of geographic barriers and historical systemic inequities.^[29,31]^

Most reopening strategies were also applied uniformly, with fewer than one in ten prioritized. These strategies largely addressed the mental health impacts of previous strategies on populations such as students and Long-Term Care Home and Retirement Home residents and families. Earlier engagement with communities may have allowed for more tailored measures from the onset, balancing public health goals with the need to minimize harm to priority populations, in keeping with established public health principles.^[32]^

We also explored how health equity language was used. Equity was frequently referenced, even when it was unclear whether the strategies were implemented equitably. For example, Ontario’s vaccine certificate policy (“vaccine passports”) highlighted an intent to create safer public spaces and promote “equitable protection” against COVID-19.^[33]^ However, implementation was uniform, and did not account for access barriers experienced by marginalized populations, such as individuals lacking government-issued photo ID or access to printing services.^[23,29]^ The reverse is also possible, where uniform policies may have benefited some populations, even when this was not their explicit intent. For example, $2.3 million was allocated to support internationally trained nurses to obtain licensure and employment to support workforce shortages and reduce health system pressures (Appendix D). Internationally trained nurses often face systemic barriers to employment, which may have been alleviated by these measures. However, these examples do not inherently represent an equity-oriented pandemic response. An equitable pandemic response requires deliberate efforts to reduce disparities in exposure, vulnerability, and consequences by centering populations most affected by severity risk and structural injustice, rather than relying on incidental benefits from broader system investments.^[3,7,10]^ Our findings highlight the need to examine how health equity language is used in policy development to ensure it meaningfully informs decision-making.

In summary, the majority of Ontario’s COVID-19 response strategies were uniform, with prioritized strategies emerging later and concentrated largely on vaccines and the health workforce. The overall balance between prioritized and uniform policies likely did not reflect the magnitude of disproportionate impacts experienced by marginalized communities in the province. Implementation challenges further limited the effectiveness of prioritized strategies meant to protect at-risk populations. In one example, a pop-up clinic in Toronto’s Chinatown (a densely populated neighbourhood with a higher proportion of racialized residents) was overtaken by people outside the community and implemented without community consultation, leading to frustration and feelings of disrespect among local community members.^[34,35]^ This illustrates how even prioritized policies can fall short without equity-informed implementation.

There are limitations to this study. First, interpreting the boundaries of the definitions for uniform versus prioritized strategies was complex. This required our team to consistently reflect on biases and iteratively code our data, following review and input from a multidisciplinary team, including those with expertise in prioritized versus uniform public health strategies in other infectious disease contexts. Second, coding was guided by the rationale described for each strategy; however, rationales and intended beneficiary populations were not always clearly or fully reported, meaning some strategies may have been miscategorized. Third, we did not include municipal level strategies or efforts by community organizations, both of which had a significant role during COVID-19 in promoting health equity and ensuring effective implementation of uniform and prioritized policies.^[36]^ Given Ontario’s decentralized public health system, local public health units adapted many province-wide measures using local data, community relationships and contextual knowledge; such adaptations are not captured in this analysis.

## CONCLUSIONS

The early response to the COVID-19 pandemic was largely uniform. Prioritized strategies became more prominent over time, over one year into the response, and focused primarily on vaccines and workforce strategies. Our findings highlight the need to apply a health equity lens more consistently and deliberately from the outset of future public health emergencies.

## Data Availability

All data produced in the present study are available upon reasonable request to the authors

## Acknowledgements

We acknowledge Joshua Pratt for his role in coding the public health strategies and Bridget Williams for supporting manuscript preparation.

## Data sharing statement

Data are included in the appendices.

## Patient and public engagement

Patients and the public were not involved in the design or conduct of this study.

## APPENDICES

Appendix A: The Canadian Institute for Health Information’s Data Dictionary for the COVID-19 Intervention Timeline Tool.

Appendix B: Definitions and instructions for coding

Appendix C: Data used to calculate the percent of uniform versus prioritized strategies by strategy category without re-opening and rollback strategies for Figure 2.

Appendix D: Dataset

## REFERENCES

1. Trauer JM, Dodd PJ, Gomes MGM, Gomez GB, Houben RMGJ, McBryde ES. The importance of heterogeneity to the epidemiology of tuberculosis. Clin Infect Dis. 2018;1;69(1):159–166. doi:10.1093/cid/ciy938

2. Anderson SJ, Cherutich P, Kilonzo N, Cremin I, Fecht D, Kimanga D, et al. Maximising the effect of combination HIV prevention through prioritisation of the people and places in greatest need: A modelling study. The Lancet. 2014;384(9939):249–56. doi:10.1016/S0140-6736(14)61053-9

3. Public Health Agency of Canada. From risk to resilience: An equity approach to COVID-19 [Internet]. 2020 [cited 2023 Jun 13]. Available from: https://www.canada.ca/en/public-health/corporate/publications/chief-public-health-officer-reports-state-public-health-canada/from-risk-resilience-equity-approach-covid-19.html.

4. Beland LP, Brodeur A, Wright T. The short-term economic consequences of covid-19: Exposure to disease, remote work and government response [PLOS ONE,] [Internet]. 2023. Available from: https://doi.org/10.1371/journal.pone.0270341. doi:10.1371/journal.pone.0270341.

5. Blau FD, Meyerhofer PA, Koebe J. Essential and Frontline Workers in the COVID-19 Crisis [Internet]. 2022. Available from: https://econofact.org/essential-and-frontline-workers-in-the-covid-19-crisis.

6. Bambra C, Riordan R, Ford J, Matthews F. The COVID-19 pandemic and health inequalities. J Epidemiol Community Health. 2020;74(11):964–8. doi:10.1136/jech-2020-214401

7. Ismail SJ, Tunis MC, Zhao L, Quach C. Navigating inequities: a roadmap out of the pandemic. BMJ Glob Health. 2021. doi:10.1136/bmjgh-2020-004087.

8. Baral S, Logie CH, Grosso A, Wirtz AL, Beyrer C. Modified social ecological model: A tool to guide the assessment of the risks and risk contexts of HIV epidemics. BMC Public Health. 2013;13(1):482. doi:10.1186/1471-2458-13-482

9. Braveman PA, Kumanyika S, Fielding J, LaVeist T, Borrell LN, Manderscheid R, et al. Health Disparities and Health Equity: The Issue Is Justice. Am J Public Health. 2011. doi:10.2105/AJPH.2010.300062

10. Peterson A, Charles V, Yeung D, Coyle K. The Health Equity Framework: A Science- and Justice-Based Model for Public Health Researchers and Practitioners. Health Promotion Practice. 2021;22(6):741–6. doi:10.1177/1524839920950730

11. Statistics Canada. Census of Population [Internet]. [cited 2023 Jun 13]. Available from: https://www12.statcan.gc.ca/census-recensement/index-eng.cfm?MM=1.

12. Canadian Agency for Drugs and Technolgoies in Health. Environmental Scan Process [Internet]. 2021 [cited 2023 Jun 10]. Available from: https://www.cdaamc.ca/sites/default/files/pdf/FINAL_Env%20Scan%20External%20Process.pdf.

13. Canadian Institute for Health Information. Canadian COVID-19 Intervention Timeline [Internet]. 2022 [cited 2023 Jun 13]. Available from: https://www.cihi.ca/en/canadian-covid-19-intervention-timeline.

14. Ma H, Chan AK, Baral SD, Fahim C, Straus S, Sander B, et al. Which Curve Are We Flattening? The Disproportionate Impact of COVID-19 Among Economically Marginalized Communities in Ontario, Canada, Was Unchanged From Wild-Type to Omicron. Open Forum Infect Dis. 2023;10(1):690. doi:10.1093/ofid/ofac690

15. Ontario Newsroom. Statement from Premier Ford, Minister Elliott, and Minister Lecce on the 2019 Novel Coronavirus (COVID-19 [Internet]. 2020 [cited 2023 Jun 13]. Available from: https://news.ontario.ca/en/statement/56270/statement-from-premier-ford-minister-elliott-and-minister-lecce-on-the-2019-novel-coronavirus-covid-19.

16. Cevik M, Baral SD. Networks of SARS-CoV-2 transmission. Science. 2021;373(6551):162–3. doi:10.1126/science.abg0842.

17. Macintyre S. Prevention and the reduction of health inequalities. BMJ. 2000. doi:10.1136/bmj.320.7246.1399

18. Thomson K, Bambra C, McNamara C, Huijts T, Todd A. The effects of public health policies on population health and health inequalities in European welfare states: protocol for an umbrella review. Syst Rev. 2016. doi:10.1186/s13643-016-0235-3.

19. Straus SE, Kasperavicius D, Lee T on behalf of the IWG. Intersectionality & Knowledge Translation (KT) intersectionality guide [Internet]. 2020 [cited 2026 Oct 28]. Available from: https://knowledgetranslation.net/wp-content/uploads/Intersectionality_KT_Reflection_Workbook_20200317_FD.pdf

20. Naylor D, Basrur S, Bergeron MG, Brunham RC. Learning from SARS: Renewal of Public Health in Canada. A report of the National Advisory Committee on SARS and Public Health [Internet]. 2003 [cited 2026 Oct 28]. Available from: https://www.phac-aspc.gc.ca/publicat/sars-sras/pdf/sars-e.pdf.

21. Ritvo P, Perez DF, Wilson K, Gibson JL. Canadian national surveys on pandemic influenza preparations: pre-pandemic and per-pandemic findings. BMC Public Health. 2013;13(271).

22. Marmot M, Allen J, Goldblatt P, Boyce T, McNeish D, Grady M, et al. Fair Society, Healthy Lives: The Marmot Review — Strategic Review of Health Inequalities in England post-2010 [Internet]. London: UCL Institute of Health Equity; 2010 [cited 2023 Jun 10]. Available from: https://www.instituteofhealthequity.org/resources-reports/fair-society-healthy-lives-the-marmot-review.

23. Guay M, Maquiling A, Chen R, Lavergne V, Baysac DJ, Kokaua J, et al. Sociodemographic disparities in COVID-19 vaccine uptake and vaccination intent in Canada [Health Reports,] [Internet]. 2022. Available from: https://www.doi.org/10.25318/82-003-x202201200004-eng doi:10.25318/82-003-x202201200004-eng

24. Public Health Agency Canada. Government of Canada helps to address health and social inequities in Ontario [Internet]. 2022 [cited 2023 Jun 13]. Available from: https://www.canada.ca/en/public-health/news/2022/09/government-of-canada-helps-to-address-health-and-social-inequities-in-ontario.html.

25. Rao A, m H, Moloney G, Kwong JC. A disproportionate epidemic: COVID-19 cases and deaths among essential workers in Toronto, Canada. Ann Epidemiol. 2021;63:63–7.

26. Government of Canada. Archived: Preliminary guidance on key populations for early COVID-19 immunization [Internet]. 2020 [cited 2026 Oct 25]. Available from: https://www.canada.ca/en/public-health/services/immunization/national-advisory-committee-on-immunization-naci/guidance-key-populations-early-covid-19-immunization.html

27. Mishra S, Ma H, Moloney G, Yiu KCY, Darvin D, Landsman D, et al. Increasing concentration of COVID-19 by socioeconomic determinants and geography in Toronto, Canada: An observational study. Ann Epidemiol. 2022;65:84–92. doi:10.1016/j.annepidem.2021.07.007

28. Xia Y, Ma H, Moloney G, García HAV, Sirski M, Janjua NZ, et al. Geographic concentration of SARS-CoV-2 cases by social determinants of health in metropolitan areas in Canada: A cross-sectional study. CMAJ. 2022;194(6):195–204. doi:10.1503/cmaj.211249

29. Barrett KA, Feldman J, Trent J, Weerasinghe A, Lebovic G, Yan S, et al. COVID-19 Vaccine Confidence in Ontario and Strategies to Support Capability, Opportunity, and Motivation Among at Risk Populations [Internet]. Science Briefs of the Ontario COVID-19 Science Advisory Table; 2021. Available from: https://doi.org/10.47326/ocsat.2021.02.47.1.0 doi:10.47326/ocsat.2021.02.47.1.0

30. Brown KA, Stall NM, Vanniyasingam T, Buchan SA, Daneman N, Hillmer MP, et al. Early impact of Ontario’s COVID-19 vaccine rollout on long-term care home residents and health care workers [Internet]. Science Briefs of the Ontario COVID-19 Science Advisory Table; 2021. Available from: https://doi.org/10.47326/ocsat.2021.02.13.1.0 doi:10.47326/ocsat.2021.02.13.1.0

31. McNamee D, Randle J, Hu Z, Duchesne A, Ng RA. A profile of workers in the homelessness support sector [Internet]. 2023. Available from: https://www150.statcan.gc.ca/n1/pub/75f0002m/75f0002m2023006-eng.htm.

32. Francis-Oliviero F, Cambon L, Wittwer J, m M, Alla F. Theoretical and practical challenges of proportionate universalism: a review. Rev Panam Salud Publica. 2020;44:e110.

33. Settlement.Org. How do I get my proof of vaccination (vaccine passport)? [Internet]. Settlement.Org; [date unknown] [cited 2023 Jun 13]. Available from: https://settlement.org/ontario/health/community-and-public-health/covid-19/how-do-i-get-my-proof-of-vaccination-vaccine-passport/?utm.

34. Moon J. Chinatown vaccine pop-up filled with ‘disrespect, confusion and racism’ from health teams, local group alleges [Internet]. 2021 [cited 2023 Jun 10]. Available from: https://www.thestar.com/news/gta/chinatown-vaccine-pop-up-filled-with-disrespect-confusion-and-racism-from-health-teams-local-group/article_bed819b3-1921-52b9-bdaf-6338b6cd9e48.html.

35. Friends of Chinatown Toronto (FOCT). Systemic racism at COVID-19 Vaccine Pop-up clinics in Chinatown [Internet]. 2021 [cited 2026 Oct 28]. Available from: https://docs.google.com/document/d/18gHSsOv6fWVbq_XQy7ZWbMTOH_zVaI6qox919j4qOhI/edit?tab=t.0.

36. McKenzie K. Socio-demographic data collection and equity in covid-19 in Toronto. eClinicalMedicine. 2021;34. doi:10.1016/j.eclinm.2021.100812

